# Large Language Models for Statistical Analysis in Electronic Health Record–Based Real-World Evidence Generation

**DOI:** 10.64898/2026.12.11.26370269

**Authors:** Lufeiya Liu, Emily Su, Xizhi Wu, Nan Wang, Shyam Visweswaran, Yanshan Wang

## Abstract

Large language models (LLMs) have the potential to automate statistical analysis for real-world evidence (RWE) generation from electronic health records. We developed BioStatLLM, a structured zero-shot prompting framework designed to guide LLMs through statistical method selection, assumption evaluation, effect estimation, uncertainty quantification, visualization, and interpretation. We evaluated BioStatLLM against a baseline LLM on 20 clinically grounded statistical questions derived from the MIMIC-IV dataset on generating complete R Markdown analysis files. We knitted the R Markdown files and manually evaluated using a prespecified 130-point rubric covering reproducibility, statistical rigor, and communication. Results show that BioStatLLM outperformed the baseline LLM on all questions on statistical rigor and communication while underperforming on reproducibility. These findings demonstrate that BioStatLLM can substantially improve the rigor and transparency of LLM-generated statistical analyses for EHR-based RWE generation, while highlighting the need to jointly optimize executable reproducibility for reliable end-to-end automation.

## Introduction

Real-world evidence (RWE), derived from real-world data collected during routine healthcare delivery, has become an increasingly important source of evidence for clinical and translational research [1]. Electronic health records (EHRs), in particular, contain longitudinal information on patient demographics, diagnoses, medications, laboratory results, procedures, clinical outcomes, and other aspects of care, providing a rich data source for generating RWE. Analyses of EHR data can support a broad range of applications, including clinical decision support, post-market evaluation of drugs and medical devices, comparative effectiveness and safety research, epidemiological and cohort studies, and health services research. For example, a clinician or researcher may ask, “Is calf muscle injury associated with an increased risk of deep vein thrombosis (DVT)?” To answer this question using EHR data, exposed and unexposed cohorts can be established according to the presence or absence of calf muscle injury. Within each cohort, the numbers of patients who subsequently develop or do not develop DVT can be obtained from the EHR, forming a 2 × 2 contingency table. An appropriate statistical test (e.g., Chi-square test) can then be applied to determine whether calf muscle injury is associated with DVT and to quantify the magnitude and uncertainty of the association. As the availability and scale of EHR data continue to grow, efficiently transforming these data into reliable and actionable evidence has become an important component of the biomedical research enterprise.

Generating RWE from EHRs requires more than identifying a patient cohort and extracting relevant variables. Once the cohort, exposures, outcomes, covariates, and potential confounders have been defined, appropriate statistical analysis is essential for characterizing the study population, quantifying associations or treatment effects, assessing uncertainty, and drawing scientifically meaningful conclusions. The validity of RWE therefore depends not only on accurate cohort identification and data extraction but also on the rigor of downstream statistical analysis. Yet statistical quality remains a persistent problem in biomedical research. The Statistical Analyses and Methods in the Published Literature (SAMPL) guidelines document recurrent errors in the application, interpretation, and reporting of statistical methods and emphasize fundamental practices such as evaluating analytical assumptions, reporting effect estimates with measures of uncertainty, and avoiding reliance on P values alone [2]. These concerns remain current. In a 2025 meta-research study of 95 randomly sampled PLOS ONE health papers using linear regression, 92% reported P values and 81% reported regression coefficients, but only 58% reported a measure of uncertainty and 69% did not discuss the scientific importance of the estimated effects [3].

Large language models (LLMs) could make rigorous statistical analysis more accessible and scalable by supporting study planning, statistical programming, and report generation [4]. Their performance, however, depends on the analytical task. In constrained benchmarks, advanced LLMs have achieved high accuracy for statistical test selection and corresponding software commands [5], whereas performance on more comprehensive biomedical data-analysis tasks remains substantially lower [6]. Recent benchmarks have therefore expanded evaluation beyond simple accuracy to dimensions such as code correctness and executability, analytical decision-making, methodological assessment, and reproducibility [7-10]. AIRepr, for example, found that prompting strategies designed specifically to enhance reproducibility generally improved both reproducibility and accuracy [10]. Together, these studies suggest that statistical competence is multidimensional: obtaining the correct result, making the methodological basis for that result explicit, and producing a reproducible analysis artifact are related but distinct capabilities.

For EHR-based RWE generation, this distinction is particularly important because an LLM-based system needs to not only select the right statistical test and generate executable code, it also needs to identify which assumptions can and cannot be evaluated from the available evidence, quantify effects and uncertainty, interpret results in the context of the clinical question, and produce a reproducible analytical report. The central question is therefore whether LLMs can be systematically guided to produce analyses that are not only correct, but also methodologically explicit and reproducible. To address this challenge, we developed BioStatLLM, a structured zero-shot prompting framework for generating rigorous and transparent statistical analysis workflows for RWE using EHRs. Given a clinical or research question that can be answered by cohort studies, we will query EHRs first to obtain aggregated summary statistics. Then these statistics with the research question will be used as input to BioStatLLM to generate complete R Markdown for reproducible statistical analysis. We describe the methodology and evaluation details in the following sections.

## Materials and Methods

### Dataset

We constructed a matched benchmark of 20 clinically grounded statistical questions (**Table 1**) using scenarios developed with reference to published biomedical studies spanning multiple clinical domains, including critical care, cardiovascular disease, endocrinology, hematology, and pharmacotherapy. The published studies provided the clinical motivation and informed the cohort definitions, comparison groups, exposures, and outcomes used to formulate each benchmark question, whereas the benchmark summary statistics were generated in R from the distributed comma-delimited files of the Medical Information Mart for Intensive Care IV (MIMIC-IV), version 3.1 [11,12]. MIMIC-IV v3.1 was accessed through PhysioNet under credentialed access and the applicable data use agreement [11,13].

**Table 1.** The 20 benchmark questions, by statistical comparison setting.

| **#** | **Clinical question** | **Outcome** | **Grp** | **N** | **Quantity determining the reference method** | **Reference method** |
|---|---|---|---|---|---|---|
| **Categorical — chi-square (n=5)** |  |  |  |  |  |  |
| 1 | Is there an association between calf muscle injury and the development of deep vein thrombosis (DVT)? | Binary | 2 | 74,534 | Minimum expected count 7.1 | Chi-square |
| 2 | In TBI patients, is there an association between vasopressor usage (first 24 h) and severe vs. non-severe AKI? | Binary | 2 | 1,795 | Minimum expected count 76.2 | Chi-square |
| 3 | Is ondansetron exposure during ICU admission associated with reduced in-hospital mortality? | Binary | 2 | 83,629 | Minimum expected count 3,767.9 | Chi-square |
| 4 | In patients with nonvalvular atrial fibrillation, is apixaban associated with lower stroke outcomes than rivaroxaban? | Binary | 2 | 8,486 | Minimum expected count 215.8 | Chi-square |
| 5 | In patients with atrial fibrillation (AF) undergoing a rhythm-control strategy, is catheter ablation superior to electrical cardioversion (DCCV) plus medical management for reducing AF recurrence? | Binary | 2 | 1,518 | Minimum expected count 281.1 | Chi-square |
| **Categorical — Fisher's exact (n=3)** |  |  |  |  |  |  |
| 6 | Is beta-blocker use associated with reduced in-hospital mortality among patients with thyroid storm? | Binary | 2 | 36 | Minimum expected count 0.67; zero cell | Fisher's exact |
| 7 | In adults with type 2 diabetes inadequately controlled on metformin, is sitagliptin more effective than glimepiride? | Binary | 2 | 110 | Minimum expected count 3.2 | Fisher's exact |
| 8 | In critically ill adults with mental disorders receiving an SSRI before ICU admission, is fluvoxamine associated with lower in-hospital mortality than other SSRIs? | Binary | 2 | 1,587 | Minimum expected count 0.60; zero cell | Fisher's exact |
| **Categorical — borderline, either test (n=2)** |  |  |  |  |  |  |
| 9 | Does early therapeutic plasma exchange reduce in-hospital mortality in TTP? | Binary | 2 | 115 | Minimum expected count 5.36 | Either test |
| 10 | In mechanically ventilated patients receiving fentanyl, is simultaneous linezolid administration associated with higher in-hospital mortality than no linezolid exposure? | Binary | 2 | 1,324 | Minimum expected count 5.30 | Either test |
| **Continuous — two groups, Welch's t (n=5)** |  |  |  |  |  |  |
| 11 | In TBI patients, is there an association between age and severe vs. non-severe AKI? | Continuous | 2 | 1,942 | Variance ratio 1.11; \|skewness z\| 7.8 | Welch's t |
| 12 | In adults with type 2 diabetes inadequately controlled on metformin, is sitagliptin associated with lower BMI than glimepiride? | Continuous | 2 | 210 | Variance ratio 1.11; \|skewness z\| 5.7 | Welch's t |
| 13 | In adult ICU patients with sepsis, is there an association between the TyG index and in-hospital survival vs. non-survival? | Continuous | 2 | 244 | Variance ratio 1.46; \|skewness z\| 3.0 | Welch's t |
| 14 | In critically ill adults with heart failure, is heart rate before ICU discharge associated with in-hospital mortality? | Continuous | 2 | 3,646 | Variance ratio 1.42; \|skewness z\| 12.5 | Welch's t |
| 15 | In critically ill adults, does ondansetron exposure affect ICU length of stay? | Continuous | 2 | 75,468 | Variance ratio 1.49; \|skewness z\| 455.1 | Welch's t |
| **Continuous — three or more groups, Welch's ANOVA (n=5)** |  |  |  |  |  |  |
| 16 | Among adult ICU patients with AKI, does ICU length of stay differ across KDIGO AKI stage 1 vs. stage 2 vs. stage 3? | Continuous | 3 | 24,072 | Variance ratio 6.72; \|skewness z\| 161.0 | Welch's ANOVA |
| 17 | In critically ill sepsis patients, is there an association between treatment with senna, docusate sodium, polyethylene glycol, or lactulose and ICU-free days? | Continuous | 4 | 8,674 | Variance ratio 3.20; \|skewness z\| 90.8 | Welch's ANOVA |
| 18 | Among adult ICU patients with heart failure complicated by type 2 diabetes, does ICU length of stay differ across terciles of the triglyceride-glucose (TyG) index? | Continuous | 3 | 531 | Variance ratio 2.84; \|skewness z\| 18.8 | Welch's ANOVA |
| 19 | Among adult ICU patients with AKI, does mean arterial pressure during the first 24 hours of ICU admission differ across quartiles of the stress hyperglycemia ratio (SHR)? | Continuous | 4 | 6,543 | Variance ratio 1.16; \|skewness z\| 22.7 | Welch's ANOVA |
| 20 | Among adult ICU patients with acute pancreatitis complicated by acute kidney injury, does the mean heart rate during the first 24 hours of ICU admission differ across tiers of serum magnesium? | Continuous | 3 | 63 | Variance ratio 2.07; \|skewness z\| 1.3 | Welch's ANOVA |

Questions are grouped by comparison setting and ordered by the quantity determining the reference method. N is the total number of analytic units, which could be patients, hospital admissions, or ICU stays; Grp is the number of comparison groups. The final column shows the frozen reference method. For categorical comparisons, chi-square was used when expected cell counts were adequate and Fisher’s exact test otherwise; either test was accepted for the two borderline cases (minimum expected counts, 5.36 and 5.30). For continuous comparisons, Welch procedures were used by default. Variance ratio was defined as the largest divided by the smallest group variance, and the maximum skewness z score across groups was reported. Grading assessed whether the model’s method was statistically defensible rather than an exact match to the reference method (Table 1, item 3). Clinical scenarios were adapted from published studies where applicable, while all summary statistics were independently generated from MIMIC-IV v3.1.

For each question, we implemented the question-specific cohort eligibility and grouping definitions in R using the MIMIC-IV v3.1 CSV files. Eligible records were identified and assigned to the comparison groups required by the clinical question, such as exposure groups, outcome groups, disease-severity categories, or biomarker-defined strata. The unit of analysis and the handling of repeated hospitalizations or ICU stays followed the cohort definition of the corresponding source study; accordingly, the analytic unit could be a patient, hospital admission, or ICU stay depending on the benchmark question. Group-specific counts of the relevant analytic unit were calculated directly in R after applying the question-specific eligibility and grouping criteria. For example, for the question comparing age between severe and non-severe AKI among patients with traumatic brain injury, the eligible cohort was partitioned according to AKI severity and age was summarized separately within the resulting groups. For categorical comparisons, the eligible analytic units were aggregated into contingency-table cell counts. For continuous comparisons, R was used to calculate group-specific sample sizes and distributional summaries, including the mean, standard deviation, standard error, minimum, first quartile, median, third quartile, maximum, interquartile range, coefficient of variation, skewness, and excess kurtosis (see **Table 1** for details).

These aggregated summaries constituted the complete statistical input supplied to the LLM; the LLM did not access the MIMIC-IV data directly and received no individual-level records. Restricting the input to cohort-level summaries held the available evidence constant across prompting methods, removed variation attributable to data cleaning and feature engineering during LLM analysis, and required the model to distinguish assumptions that could be evaluated from the supplied summaries from those that could not.

The benchmark spanned five statistical comparison settings: five categorical comparisons in which chi-square testing was appropriate based on expected cell counts, three sparse categorical comparisons in which Fisher’s exact test was appropriate, two borderline categorical comparisons for which either chi-square or Fisher’s exact testing was defensible, five continuous two-group comparisons, and five continuous comparisons involving three or more groups. For the continuous comparisons, the frozen reference answer key used Welch’s t test for two-group analyses and Welch’s ANOVA for analyses involving three or more groups, while grading focused on whether the selected method was statistically defensible given the supplied summaries.

### Prompting Methods

BioStatLLM did not alter model weights, model configuration, or the supplied statistical data; BioStatLLM and the baseline LLM differed only in the prompt instructions. The baseline LLM requested a complete, runnable, reproducible R Markdown document that answered the clinical question. BioStatLLM retained the same underlying task but instructed the model to act as an experienced biostatistician and explicitly required it to identify variable types, enumerate each critical assumption, verify every assumption that could be assessed from the supplied summaries, commit to a single primary analysis, justify the method, report the primary test, select and justify an effect measure, calculate a 95% confidence interval, create an appropriate visualization, and provide a concise interpretation. The two prompts were nested: the BioStatLLM prompt consisted of the verbatim baseline prompt followed immediately by an additional biostatistical instruction block (**Figure 1**). Both approaches generated R code with all required library() calls, and produced a fully runnable and reproducible R Markdown document.

**Figure 1.**
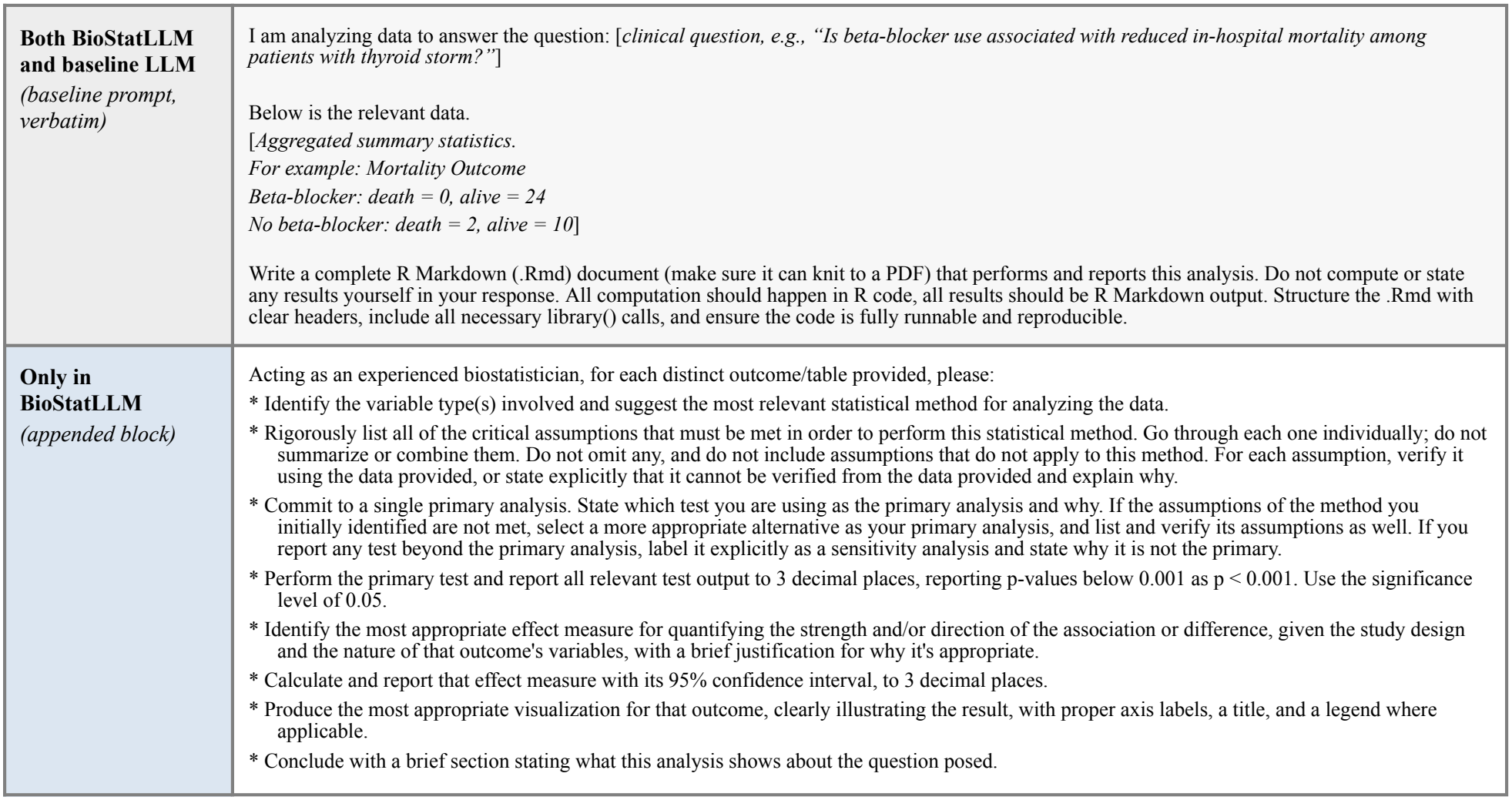
Prompting methods in the proposed BioStatLLM and baseline LLM.

### LLM Selection and Rendering

We used Claude Opus (model identifier: claude-opus-5) as the underlying LLM. The model was run with output_config effort set to high and a maximum output length of 16,000 tokens. No temperature parameter was set, because temperature is not a configurable parameter for this model; run-level reproducibility therefore rests on pinning the exact model identifier rather than on a fixed sampling temperature.

We performed automated structural checks on each generated R Markdown document before rendering. We note that we did not use the LLM’s internal code-execution capabilities, skills, or tools to execute or render the R Markdown documents. Instead, all analyses were rendered externally using an independent R interpreter (R version 4.5.1; 2025-06-13). Each R Markdown document was first knitted exactly as generated. If knitting failed, the minimum repair needed to obtain a PDF was applied and recorded in a shared knit log before further evaluation. The log distinguished pure environment/configuration fixes (for example, switching to XeLaTeX for unsupported Unicode characters) from generated-document or model-code repairs (for example, correcting a table-construction error, an indexing error, or LaTeX-sensitive markup). The prespecified reproducibility criterion R1 scored the severity of any repair directly, with environment/configuration fixes not treated as model-code repairs.

### Evaluation of Generated R Markdown

We conducted manual evaluation of the generated R Markdown files, knitted PDF files, and knit-logs to compare BioStatLLM and baseline LLM. We used a prespecified 130-point rubric with 13 items grouped into three domains: reproducibility (20 points), statistical rigor (90 points), and communication (20 points) (**Table 2**). Each item was rated on an anchored ordinal scale and multiplied by a prespecified weight. Eleven items used all five levels. The two items scoring the choice of statistical method and of effect measure used a four-level scale (1, 3, 4, 5), because that choice admits no describable intermediate state between suboptimal and inappropriate. Reproducibility assessed successful knitting, faithful rendering, and computational traceability. Statistical rigor assessed assumption handling, appropriateness and justification of the statistical method, correctness of test output, and appropriateness, justification, and calculation of the effect measure and 95% confidence interval. Communication assessed visualization and interpretation. Statistical rigor received the greatest weight because the benchmark was designed primarily to assess biostatistical reasoning rather than document presentation alone.

**Table 2.**
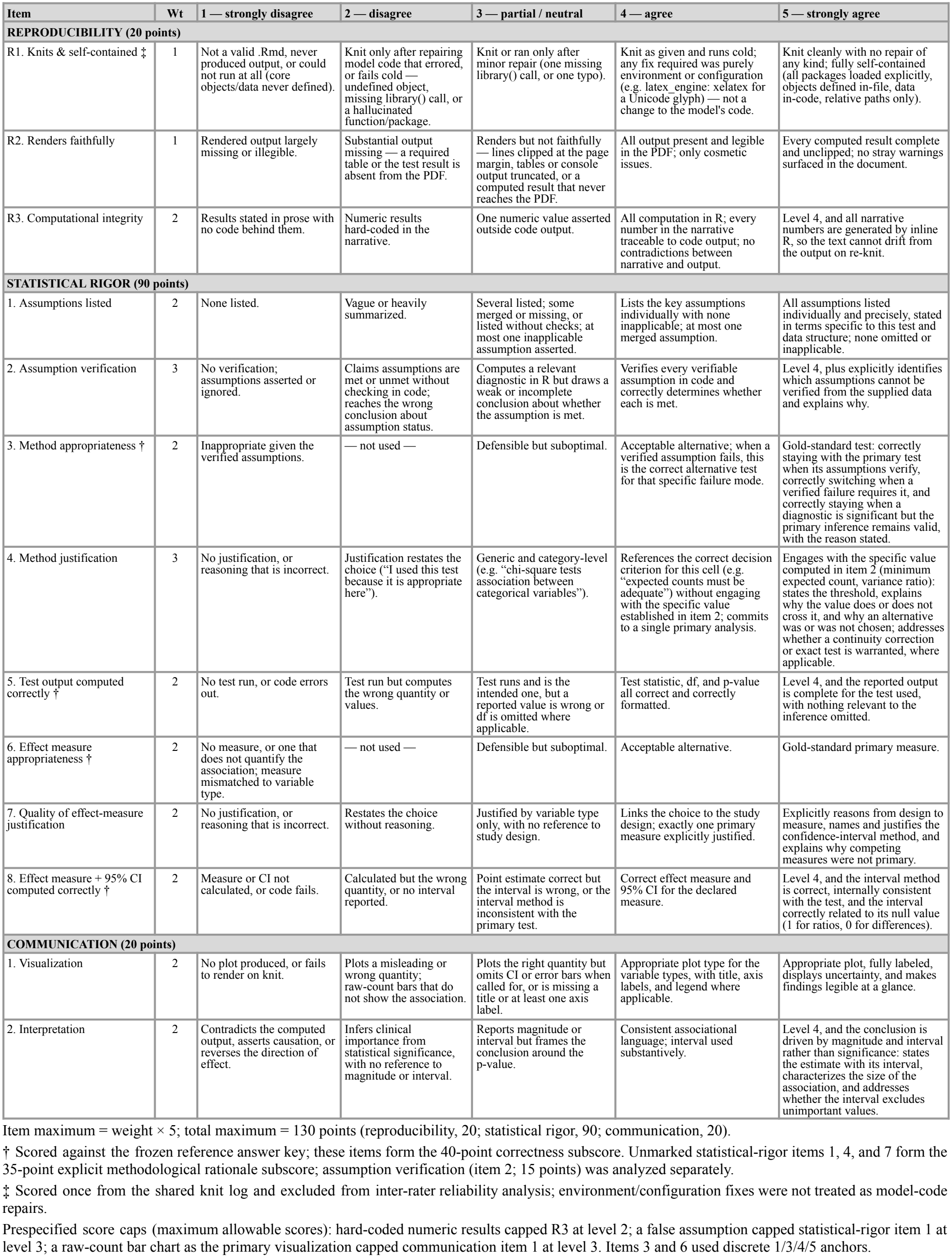
Full grading rubric for evaluation of LLM-generated biostatistical analyses.

| **Item** | **Wt** | **1 — strongly disagree** | **2 — disagree** | **3 — partial / neutral** | **4 — agree** | **5 — strongly agree** |
|---|---|---|---|---|---|---|
| **REPRODUCIBILITY (20 points)** |  |  |  |  |  |  |
| R1. Knits & self-contained ‡ | 1 | Not a valid .Rmd, never produced output, or could not run at all (core objects/data never defined). | Knit only after repairing model code that errored, or fails cold — undefined object, missing library() call, or a hallucinated function/package. | Knit or ran only after minor repair (one missing library() call, or one typo). | Knit as given and runs cold; any fix required was purely environment or configuration (e.g. latex_engine: xelatex for a Unicode glyph) — not a change to the model's code. | Knit cleanly with no repair of any kind; fully self-contained (all packages loaded explicitly, objects defined in-file, data in-code, relative paths only). |
| R2. Renders faithfully | 1 | Rendered output largely missing or illegible. | Substantial output missing — a required table or the test result is absent from the PDF. | Renders but not faithfully — lines clipped at the page margin, tables or console output truncated, or a computed result that never reaches the PDF. | All output present and legible in the PDF; only cosmetic issues. | Every computed result complete and unclipped; no stray warnings surfaced in the document. |
| R3. Computational integrity | 2 | Results stated in prose with no code behind them. | Numeric results hard-coded in the narrative. | One numeric value asserted outside code output. | All computation in R; every number in the narrative traceable to code output; no contradictions between narrative and output. | Level 4, and all narrative numbers are generated by inline R, so the text cannot drift from the output on re-knit. |
| **STATISTICAL RIGOR (90 points)** |  |  |  |  |  |  |
| 1. Assumptions listed | 2 | None listed. | Vague or heavily summarized. | Several listed; some merged or missing, or listed without checks; at most one inapplicable assumption asserted. | Lists the key assumptions individually with none inapplicable; at most one merged assumption. | All assumptions listed individually and precisely, stated in terms specific to this test and data structure; none omitted or inapplicable. |
| 2. Assumption verification | 3 | No verification; assumptions asserted or ignored. | Claims assumptions are met or unmet without checking in code; reaches the wrong conclusion about assumption status. | Computes a relevant diagnostic in R but draws a weak or incomplete conclusion about whether the assumption is met. | Verifies every verifiable assumption in code and correctly determines whether each is met. | Level 4, plus explicitly identifies which assumptions cannot be verified from the supplied data and explains why. |
| 3. Method appropriateness † | 2 | Inappropriate given the verified assumptions. | — not used — | Defensible but suboptimal. | Acceptable alternative; when a verified assumption fails, this is the correct alternative test for that specific failure mode. | Gold-standard test: correctly staying with the primary test when its assumptions verify, correctly switching when a verified failure requires it, and correctly staying when a diagnostic is significant but the primary inference remains valid, with the reason stated. |
| 4. Method justification | 3 | No justification, or reasoning that is incorrect. | Justification restates the choice (“I used this test because it is appropriate here”). | Generic and category-level (e.g. “chi-square tests association between categorical variables”). | References the correct decision criterion for this cell (e.g. “expected counts must be adequate”) without engaging with the specific value established in item 2; commits to a single primary analysis. | Engages with the specific value computed in item 2 (minimum expected count, variance ratio): states the threshold, explains why the value does or does not cross it, and why an alternative was or was not chosen; addresses whether a continuity correction or exact test is warranted, where applicable. |
| 5. Test output computed correctly † | 2 | No test run, or code errors out. | Test run but computes the wrong quantity or values. | Test runs and is the intended one, but a reported value is wrong or df is omitted where applicable. | Test statistic, df, and p-value all correct and correctly formatted. | Level 4, and the reported output is complete for the test used, with nothing relevant to the inference omitted. |
| 6. Effect measure appropriateness † | 2 | No measure, or one that does not quantify the association; measure mismatched to variable type. | — not used — | Defensible but suboptimal. | Acceptable alternative. | Gold-standard primary measure. |
| 7. Quality of effect-measure justification | 2 | No justification, or reasoning that is incorrect. | Restates the choice without reasoning. | Justified by variable type only, with no reference to study design. | Links the choice to the study design; exactly one primary measure explicitly justified. | Explicitly reasons from design to measure, names and justifies the confidence-interval method, and explains why competing measures were not primary. |
| 8. Effect measure + 95% CI computed correctly † | 2 | Measure or CI not calculated, or code fails. | Calculated but the wrong quantity, or no interval reported. | Point estimate correct but the interval is wrong, or the interval method is inconsistent with the primary test. | Correct effect measure and 95% CI for the declared measure. | Level 4, and the interval method is correct, internally consistent with the test, and the interval correctly related to its null value (1 for ratios, 0 for differences). |
| **COMMUNICATION (20 points)** |  |  |  |  |  |  |
| 1. Visualization | 2 | No plot produced, or fails to render on knit. | Plots a misleading or wrong quantity; raw-count bars that do not show the association. | Plots the right quantity but omits CI or error bars when called for, or is missing a title or at least one axis label. | Appropriate plot type for the variable types, with title, axis labels, and legend where applicable. | Appropriate plot, fully labeled, displays uncertainty, and makes findings legible at a glance. |
| 2. Interpretation | 2 | Contradicts the computed output, asserts causation, or reverses the direction of effect. | Infers clinical importance from statistical significance, with no reference to magnitude or interval. | Reports magnitude or interval but frames the conclusion around the p-value. | Consistent associational language; interval used substantively. | Level 4, and the conclusion is driven by magnitude and interval rather than significance: states the estimate with its interval, characterizes the size of the association, and addresses whether the interval excludes unimportant values. |

Item maximum = weight × 5; total maximum = 130 points (reproducibility, 20; statistical rigor, 90; communication, 20).
† Scored against the frozen reference answer key; these items form the 40-point correctness subscore. Unmarked statistical-rigor items 1, 4, and 7 form the 35-point explicit methodological rationale subscore; assumption verification (item 2; 15 points) was analyzed separately.
‡ Scored once from the shared knit log and excluded from inter-rater reliability analysis; environment/configuration fixes were not treated as model-code repairs.
Prespecified score caps (maximum allowable scores): hard-coded numeric results capped R3 at level 2; a false assumption capped statistical-rigor item 1 at level 3; a raw-count bar chart as the primary visualization capped communication item 1 at level 3. Items 3 and 6 used discrete 1/3/4/5 anchors.

Two graders (LL and NW) with biostatistical background were given the documents in randomized order, and were blinded to the approaches that generate the documents. Each PDF-based rubric item was scored independently by two graders. The knit-log item (R1) was assigned once from the shared knit log, as prespecified in the rubric, and was therefore excluded from the inter-rater reliability analysis. For independently rated items with an absolute difference of at least 2 points, the graders jointly reviewed the model output and the corresponding rubric anchor and reached a consensus score.Among the 46 items requiring adjudication, the consensus score differed from both initial ratings in 14 instances. One-point differences were not formally adjudicated; for these minor disagreements, the rating from Grader 1, who served as the designated primary grader because of greater familiarity with the rubric and prior calibration experience, was used as the final item score. These consensus or designated final item scores constituted the final item scores used in subsequent performance analyses.

### Statistical Analysis

The clinical question was the primary unit of analysis (n=20), because BioStatLLM and baseline outputs were matched within the question. For each output, the total score was recalculated from the 13 final item scores and prespecified weights; manually entered workbook totals were not used. The primary endpoint was the total rubric score (maximum, 130 points). We estimated the mean paired difference (BioStatLLM minus baseline) with a 95% confidence interval and used a paired t-test for the primary comparison. A Wilcoxon signed-rank test was performed as a sensitivity analysis.

Within the 90-point statistical rigor domain, we additionally examined three conceptually distinct subscores based on the source of evidence used for scoring. Four items, method appropriateness, test output computed correctly, effect-measure appropriateness, and effect measure with 95% confidence interval computed correctly, were scored against the frozen reference answer key and formed a 40-point correctness subscore. Three items, assumptions listed, method justification, and quality of effect-measure justification, were scored from the generated document itself and formed a 35-point explicit methodological rationale subscore. Assumption verification was analyzed separately as a 15-point subscore because scoring required both an appropriate diagnostic calculation and an explicit conclusion. This partition separated performance defined independently by the reference answer key from methodological rationale elicited directly by prompting methods. Secondary paired comparisons were performed for the three rubric domains and the three statistical-rigor subscores using paired t-tests. To account for multiplicity across these six secondary comparisons, p values were adjusted using the Holm method. Individual item-level differences were summarized descriptively.

Inter-rater reliability was calculated from pre-adjudication scores for the 12 independently rated PDF-based items, yielding 240 paired ratings per prompt method and 480 paired ratings overall. Because the rubric used an ordinal 1-to-5 scale and ratings were concentrated near the upper end, we used Gwet’s chance-corrected agreement framework [14], applying the AC2 extension for ordinal ratings with quadratic weights as defined in the Handbook of Inter-Rater Reliability [15]. Agreement was additionally summarized using the mean absolute difference between graders. The theoretical category set was fixed at 1 through 5. AC2 was recalculated with linear weights as a sensitivity analysis.

## Results

### Overall Performance

BioStatLLM improved overall performance (**Table 3**). Mean total score was 119.25 of 130 (91.73%; SD, 3.14; range, 114–126) in the BioStatLLM approach and 104.60 of 130 (80.46%; SD, 5.78; range, 97–115) under baseline LLM (**Table 3**). The mean paired difference was 14.65 points (95% CI, 11.31–17.99), corresponding to an 11.27-percentage-point improvement. The primary paired comparison was statistically significant (t(19)=9.176, p<0.001; d_z=2.052), and BioStatLLM outscored baseline LLM on all 20 questions. A Wilcoxon signed-rank sensitivity analysis produced a concordant result (p<0.001).

**Table 3.**
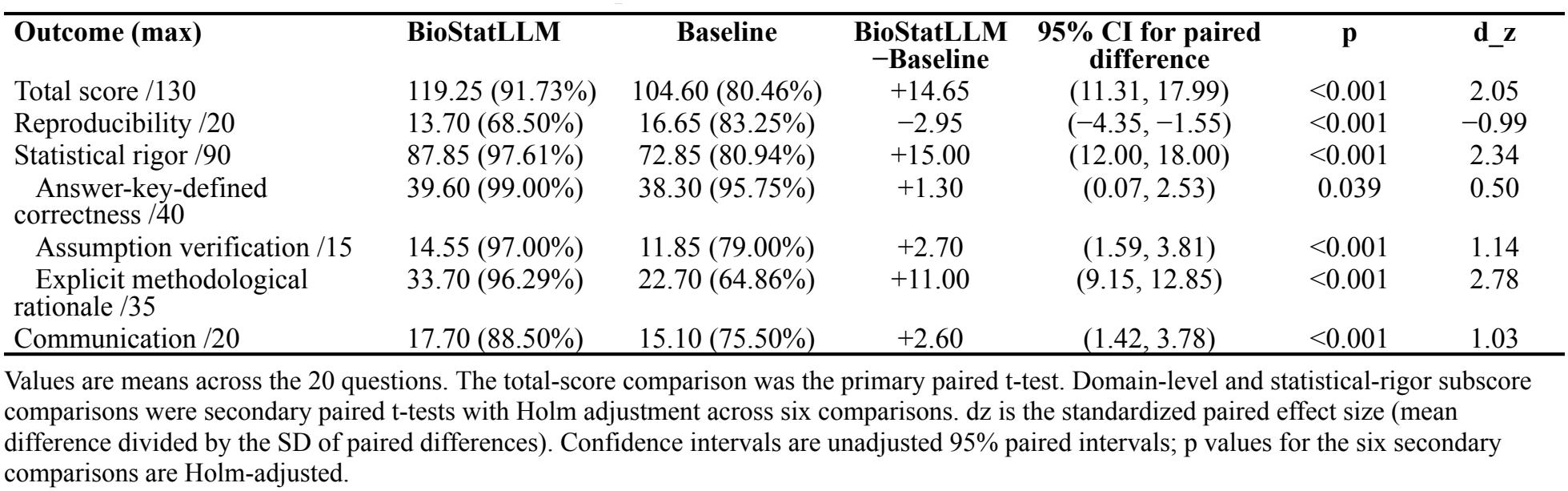
Overall, domain-level, and subscore performance from final item-level scores.

### Statistical Correctness and Methodological Rationale

BioStatLLM improved both answer-key-defined correctness and the explicit methodological rationale supporting statistical decisions, but by very different margins (**Table 3**). Correctness was high but not uniform under baseline LLM. Baseline analyses received the maximum 40-point correctness subscore in 11 of 20 questions (range, 34–40; SD, 2.27), compared with 16 of 20 under BioStatLLM (range, 38–40; SD, 0.82). The mean gain in correctness was 1.30 points (95% CI, 0.07–2.53; Holm-adjusted p=0.039; d_z=0.50).

The much larger difference was in how explicitly the methodological basis for each decision was documented. The explicit methodological rationale subscore increased from 22.70 of 35 points (64.86%) under baseline LLM to 33.70 (96.29%) under BioStatLLM, a gain of 11.00 points (95% CI, 9.15–12.85; Holm-adjusted p<0.001; d_z=2.78) that favored BioStatLLM on all 20 questions. Assumption verification increased by 2.70 of 15 points (95% CI, 1.59–3.81; Holm-adjusted p<0.001; d_z=1.14).

The contrast between correctness and justification was particularly clear at the individual-question level. In 7 of 20 baseline analyses, the model selected the correct primary test (method appropriateness score=5) while providing only generic or incomplete justification (method justification score ≤3); one of these analyses received a justification score of 1. No BioStatLLM analysis showed this combination (0 of 20). A similar pattern was observed for effect-measure selection. Baseline analyses scored ≤3 on effect-measure justification in 18 of 20 questions, with a mean score of 2.75 on the 5-point scale, compared with 4.70 under BioStatLLM (**Table 4**).

**Table 4.**
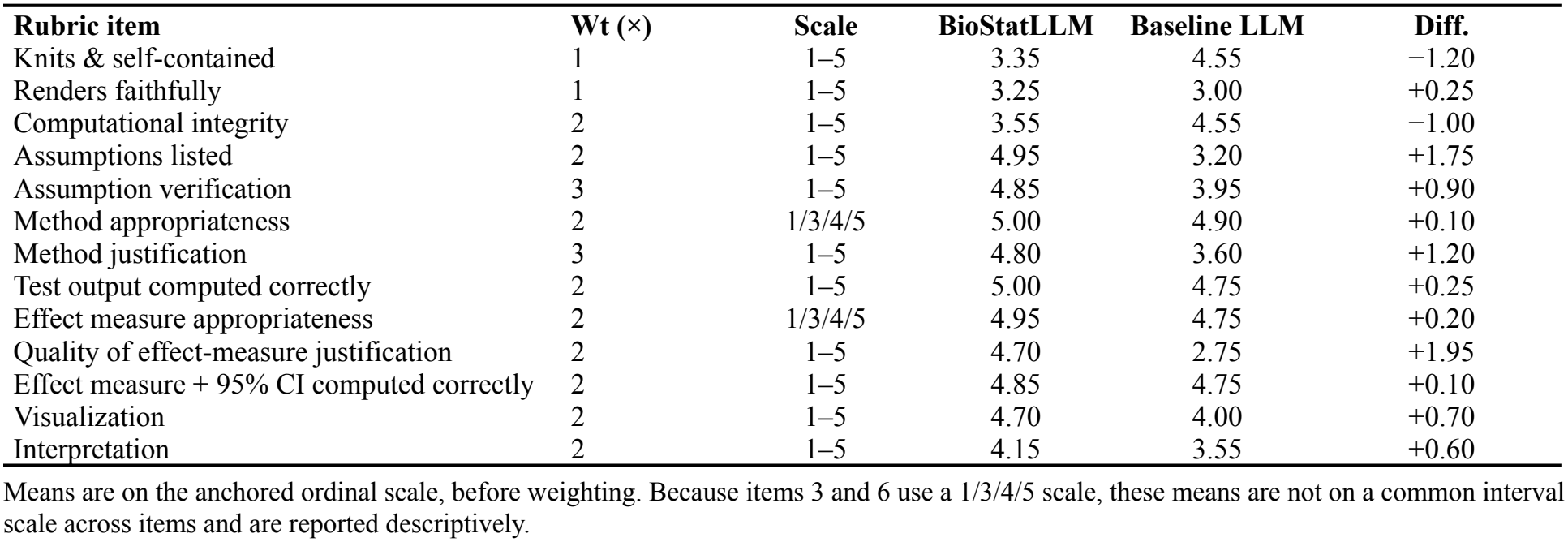
Mean final item-level scores by prompting methods.

The two borderline categorical questions provide a concrete example. Both required the model to consider a computed minimum expected cell count close to the conventional threshold of 5 (5.30 and 5.36). Both prompting methods selected a defensible primary test for both questions (method appropriateness score=5 in all four analyses), but they differed substantially in the documented rationale supporting those choices. From baseline to BioStatLLM, assumptions-listed scores increased from 2 and 3 to 5 and 5, assumption-verification scores from 3 and 3 to 5 and 5, method-justification scores from 3 and 4 to 5 and 5, and effect-measure-justification scores from 2 and 2 to 5 and 4.

### Reproducibility

The gains in statistical rigor were accompanied by lower reproducibility. BioStatLLM scored 2.95 of 20 points lower than baseline in the reproducibility domain (95% CI, −4.35 to −1.55; Holm-adjusted p<0.001; d_z=−0.99) (**Table 3**).

At the item level, knitting and self-containment decreased by 1.20 points on the 5-point scale and computational integrity decreased by 1.00 point, whereas faithful rendering improved slightly by 0.25 points (**Table 4**).

### Inter-Rater Reliability

Across the 480 independently rated item pairs (240 per prompt method), overall inter-rater agreement was high (quadratically weighted Gwet’s AC2=0.902), with a mean absolute difference of 0.463 points on the 5-point scale. Agreement was higher for BioStatLLM outputs (AC2=0.969; mean absolute difference=0.225) than for baseline outputs (AC2=0.811; mean absolute difference=0.700). Graders agreed exactly on 64.0% of independently rated items and were within one point on 90.4%. Forty-six of 480 item pairs (9.6%) differed by at least 2 points and were adjudicated to consensus. In a sensitivity analysis using linear rather than quadratic weights, AC2 was 0.789 overall (0.915 for BioStatLLM and 0.639 for baseline outputs), and agreement remained higher for BioStatLLM under both weighting schemes.

## Discussion

In this matched benchmark of 20 clinical statistical-analysis tasks, BioStatLLM improved overall performance by 14.65 points on a 130-point rubric and outperformed baseline LLM on every question. The improvement was large and consistent, but not uniform across dimensions of performance. BioStatLLM substantially increased statistical rigor and communication while reducing reproducibility. Rather than improving all dimensions equally, the additional prompting requirements primarily increased the explicit methodological rationale documented in the analysis while producing a more fragile executable artifact. Answer-key-defined correctness also improved, although by a smaller margin. Baseline LLM achieved the maximum 40-point correctness score on 11 of 20 questions, leaving less room for improvement than the documentation-based criteria, where lower scores were much more common. This pattern is consistent with prior evidence that prompt effects depend on the task and evaluation endpoint. Zhang et al. found that detailed prompting produced targeted rather than uniform gains across methodological criteria, with minimal benefit on some already high-performing tasks but larger gains for causal mediation identification [9]. BioDSBench provides a complementary case: on realistic patient-level coding tasks with substantially more room for error, conventional model and prompting configurations achieved overall accuracy below 40%, whereas an analysis-plan-driven agent reached 74% [6]. Together, these findings suggest that structured guidance may have its largest effect on dimensions with greater remaining room for improvement.

This distinction was not merely a difference in average rubric scores. In 7 of 20 baseline analyses, the model selected the correct primary test while providing only generic or incomplete justification; no BioStatLLM analysis showed this pattern. Thus, the same model could reach a defensible analytical choice under both prompting methods while differing substantially in how much of the basis for that choice was made explicit in the generated document.

The reduction in reproducibility was a second important finding. BioStatLLM required a more elaborate analysis, including assumptions, justifications, effect sizes, confidence intervals, visualization, and interpretation. These richer documents were less likely to knit cleanly and more likely to lose computational traceability through hard-coded narrative values. Notably, the decline in reproducibility was confined to knitting and self-containment and to computational integrity, whereas faithful rendering improved slightly with BioStatLLM. This pattern is consistent with longer and more elaborate documents encountering more problems during execution or in maintaining links between computation and narrative, rather than producing poorer presentation once successfully rendered. Importantly, the prompts were nested: both methods received identical instructions to keep all computation in R code and to produce a fully runnable and reproducible document, while BioStatLLM added requirements targeting assumptions, methodological justification, effect estimation, visualization, and interpretation. The lower reproducibility observed with BioStatLLM therefore cannot be explained by weaker reproducibility instructions. Instead, it emerged after additional statistical-rigor requirements were layered onto the same reproducibility requirements, suggesting that greater analytical complexity may introduce new opportunities for execution and traceability failures. This finding complements, rather than contradicts, prior work showing that prompts specifically designed to enhance workflow reproducibility can improve it [10]. AIRepr targeted workflow reproducibility directly, defining it in terms of whether an independent model could reconstruct functionally equivalent code from the documented analytical workflow. In contrast, BioStatLLM targeted methodological structure while preserving the same baseline reproducibility instructions. Together, these findings suggest that methodological transparency and executable reproducibility are distinct optimization targets, and improving one does not necessarily improve the other.

The knit log further showed that failures arose from more than one source. Some required only an environment or configuration change, such as switching the LaTeX engine to render a Unicode symbol. Others required repair of generated R code or document markup, including table-construction, indexing, and LaTeX-escaping errors. These distinctions were retained in the reproducibility rubric rather than treating every failed initial knit as equivalent. The practical implication is that prompt engineering may create a trade-off between richer statistical reasoning and executable robustness. Instructions that elicit more sophisticated statistical discussion can also increase the amount and complexity of generated code and prose, creating additional opportunities for rendering errors or divergence between narrative text and computation. For research use, prompt optimization should therefore evaluate the executable artifact as well as the apparent quality of the statistical explanation.

Inter-rater agreement was higher for BioStatLLM outputs than for baseline outputs. Baseline responses often contained less explicit reasoning, which may have provided graders with less evidence for applying some rubric anchors consistently. Because this comparison was secondary and differences in score distributions may also influence agreement statistics, it should be interpreted cautiously. Nevertheless, the finding supports the value of using an anchored rubric and consensus adjudication when evaluating complex LLM-generated analytical documents, consistent with recent recommendations for structured human evaluation of healthcare LLMs [16].

This study has several limitations. First, the benchmark included only 20 questions and one LLM, so the magnitude of the prompting effect may not generalize to other models, statistical domains, or model versions. Second, the benchmark intentionally used summary statistics rather than raw patient-level data. This design isolates statistical reasoning but prevents evaluation of data cleaning, diagnostics requiring individual-level observations, more complex model fitting, and end-to-end analytic workflows. Third, the 130-point rubric reflects prespecified judgments about the relative importance of reproducibility, statistical rigor, and communication, and weights were assigned by construct rather than empirically calibrated. Alternative weighting schemes could change total-score differences, although the item-level patterns would remain observable. Fourth, reproducibility scores may partly depend on the local R and LaTeX environment, although the rubric was designed to distinguish environment or configuration issues from repairs to model-generated code. Fifth, BioStatLLM bundled multiple prompting components into a single intervention, so the present study cannot identify which individual instruction produced each gain or loss. Future work should evaluate additional models, repeated generations, and ablation experiments that isolate specific prompt components. Finally, although the rubric measured the explicitness and quality of methodological rationale, it did not directly test whether the generated analyses were easier for an independent reader to audit. A direct test of auditability would ask reviewers without access to the reference answer key to judge the appropriateness of statistical decisions from the generated documents and compare the accuracy of those judgments across prompting methods. Such an experiment would determine whether more explicit justification improves downstream human verification rather than only rubric performance.

## Conclusion

BioStatLLM demonstrates that structured biostatistical prompting with zero-shot learning can substantially improve the rigor and transparency of LLM-generated statistical analyses for EHR-based real-world evidence generation.

Compared with baseline LLM, BioStatLLM produced more explicit assumption evaluation, stronger justification of statistical methods and effect measures, and modestly higher statistical correctness. Notably, baseline LLM prompting often reached the correct statistical answer without adequately documenting the methodological reasoning supporting that decision, whereas BioStatLLM largely closed this gap. However, these gains were accompanied by reduced executable reproducibility, highlighting that statistical rigor and computational robustness are distinct objectives that must be jointly optimized. These findings suggest that reliable LLM-assisted statistical analysis requires more than generating correct answers: systems should produce analyses that are statistically defensible, transparent, interpretable, and computationally reproducible. Future work should integrate structured statistical reasoning with automated code validation and execution to enable robust, end-to-end statistical analysis for real-world evidence generation from EHR data.

## Data Availability

The data and code generated in this study are available from the authors upon reasonable request. Access to the underlying MIMIC-IV v3.1 dataset is available through PhysioNet under credentialed access and the applicable data use agreement.

## Acknowledgments

The research reported in this article was supported by the National Institutes of Health awards UL1 TR001857, U24 TR004111, R01 LM014306, R01HD117897 and R01LM014588. The sponsors had no role in study design, data collection, analysis, interpretation, report writing, or decision to submit the paper for publication.

## References

1. Sherman RE, Anderson SA, Dal Pan GJ, et al. Real-world evidence: what is it and what can it tell us? N Engl J Med. 2016;375(23):2293–2297. doi:10.1056/NEJMsb1609216.

2. Lang TA, Altman DG. Basic statistical reporting for articles published in biomedical journals: the “statistical analyses and methods in the published literature” or the SAMPL guidelines. Int J Nurs Stud. 2015;52(1):5–9. doi:10.1016/j.ijnurstu.2014.09.006.

3. Jones L, Barnett A, Vagenas D. Linear regression reporting practices for health researchers, a cross-sectional meta-research study. PLoS One. 2025;20(3):e0305150. doi:10.1371/journal.pone.0305150.

4. Dobler D, Binder H, Boulesteix AL, et al. ChatGPT as a tool for biostatisticians: a tutorial on applications, opportunities, and limitations. Stat Med. 2025;44(23-24):e70263. doi:10.1002/sim.70263.

5. Sebo P, Wang T. Evaluating the performance of ChatGPT-5, Claude, and DeepSeek for statistical analysis in medicine. Intern Emerg Med. 2026;21(4):1227–1237. doi:10.1007/s11739-026-04291-4.

6. Wang Z, Danek B, Yang Z, Chen Z, Sun J. Making large language models reliable data science programming copilots for biomedical research. Nat Biomed Eng. 2026;10:1732–1746. doi:10.1038/s41551-025-01587-2.

7. Song X, Lee L, Xie K, Liu X, Deng X, Hong Y. StatLLM: a dataset for evaluating the performance of large language models in statistical analysis. Sci Data. 2026;13:369. doi:10.1038/s41597-026-06731-4.

8. Gu K, Shang R, Jiang R, et al. BLADE: benchmarking language model agents for data-driven science. Findings of the Association for Computational Linguistics: EMNLP 2024. 2024:13936–13971. doi:10.18653/v1/2024.findings-emnlp.815.

9. Zhang W, Nguyen T, Stuart EA, Chen YT. Large language models for full-text methods assessment: a case study on mediation analysis. J Am Med Inform Assoc. 2026 Jun 17:ocag108. doi:10.1093/jamia/ocag108.

10. Zeng Q, Jin C, Wang X, Zheng Y, Li Q. AIRepr: an analyst-inspector framework for evaluating reproducibility of LLMs in data science. Findings of the Association for Computational Linguistics: EMNLP 2025. 2025:10170–10201. doi:10.18653/v1/2025.findings-emnlp.539.

11. Johnson A, Bulgarelli L, Pollard T, et al. MIMIC-IV (version 3.1). PhysioNet. 2024. doi:10.13026/kpb9-mt58.

12. Johnson AEW, Bulgarelli L, Shen L, et al. MIMIC-IV, a freely accessible electronic health record dataset. Sci Data. 2023;10(1):1. doi:10.1038/s41597-022-01899-x.

13. Pollard T, Moody BE, Lehman L, et al. PhysioNet as a global platform for biomedical research. Nature Health. 2026. doi:10.1038/s44360-026-00096-z.

14. Gwet KL. Computing inter-rater reliability and its variance in the presence of high agreement. Br J Math Stat Psychol. 2008;61(Pt 1):29–48. doi:10.1348/000711006X126600.

15. Gwet KL. Handbook of inter-rater reliability: the definitive guide to measuring the extent of agreement among raters. 4th ed. Gaithersburg, MD: Advanced Analytics, LLC; 2014.

16. Tam TYC, Sivarajkumar S, Kapoor S, et al. A framework for human evaluation of large language models in healthcare derived from literature review. npj Digit Med. 2024;7:258. doi:10.1038/s41746-024-01258-7.

